# Sub-district spatial-temporal determinants of malaria-urogenital schistosomiasis co-endemicity among schoolchildren in Chikwawa District, Malawi: a multivariable generalized additive modelling study

**DOI:** 10.64898/2026.12.04.26369646

**Authors:** Blessings Chiepa, Priscilla Kapolo, Rex Mbewe, James Chirombo, Donnie Mategula, Themba Mzilahowa, Christopher M. Jones, J. Russell Stothard, Michelle C. Stanton

## Abstract

Malaria and urogenital schistosomiasis remain co-endemic in southern Malawi, but the determinants of sub-district spatial variation in transmission are poorly understood. This study investigated the environmental, demographic, and behavioural determinants of malaria and urogenital schistosomiasis at sub-district scale in Chikwawa District, Malawi.

Village-level data were analysed from four repeated cross-sectional school-based surveys (September 2023-March 2025) involving 2,466 school-aged children from 21 primary schools. Participants’ villages were geolocated, enabling community-level rather than school-level analyses. Spatial generalized additive models (GAMs) quantified non-linear relationships between infection risk and environmental, demographic, and behavioural factors while accounting for residual spatial dependence.

Spatial GAMs performed at least as well as non-spatial models, with a modest improvement for malaria (ΔAIC = 3.11) and a clearer improvement for urogenital schistosomiasis (UGS; ΔAIC = 29.2). Significant residual spatial smooths in both models provided further evidence of sub-district spatial heterogeneity. Malaria risk decreased with elevation (p = 0.006) but increased with surface water coverage (p = 0.031), older age (p = 0.001), and UGS co-infection (OR = 1.53, p = 0.003). Predicted malaria risk increased from below 10% to approximately 25% as surface water coverage rose from 0% to 6%. UGS risk was associated with proximity to irrigation infrastructure (p = 0.001), greater distance to health facilities (p = 0.002), surface water coverage (p = 0.015), proximity to water bodies (p = 0.023), male sex, water contact, and malaria co-infection. Malaria hotspots were concentrated mainly along the western, low-elevation corridor, whereas UGS hotspots were concentrated in south-central and eastern communities.

Despite district-wide co-endemicity, malaria and urogenital schistosomiasis exhibit distinct sub-district transmission patterns, while each infection acts as a risk factor for the other, supporting integrated screening. Spatial GAMs enable sub-district hotspot identification and can inform geographically targeted, integrated surveillance and control strategies in Malawi.

## Introduction

Malaria and urogenital schistosomiasis (UGS) remain major public health problems in Malawi (1–3), where both diseases are highly endemic and often occur in the same communities. Chikwawa, a district in the lower Shire Valley in southern Malawi is undergoing rapid environmental change through the Shire Valley Transformation Programme (SVTP) (4) and is frequently affected by extreme weather events such as floods and cyclones (5). The SVTP is a large-scale irrigation scheme that is expected to irrigate more than 40, 000 hectares of agricultural land (4). Although this irrigation is expected to improve agricultural productivity and livelihoods, it may alter vector and intermediate host habitats, potentially changing local transmission patterns of malaria and urogenital schistosomiasis (4,6).

School based surveys are increasingly used to monitor malaria and neglected tropical diseases such as schistosomiasis because they provide a low cost, practical platform for reaching school-aged children (7–9). However, geographical analyses usually assign infections to the location of the schools rather than the children’s home communities (10–16), despite many pupils travelling considerable distances between their villages and schools (14,17,18). This has the potential of misrepresenting the environmental conditions under which infections are acquired and obscure heterogeneity in transmission. For malaria, the focus for surveillance has been on under 5 children and pregnant women yet school aged children are increasingly recognised as an important reservoir for asymptomatic infections (19–24). By geolocating participants’ village of residence rather than relying on school coordinates, village-level environmental exposures can be linked more directly to where children live, enabling more geographically relevant analyses of disease risk.

Both malaria and UGS depend on freshwater ecosystems that support mosquito vectors and snail intermediate hosts. The shared habitat means that the two diseases frequently coexist within the same communities, particularly in irrigated and flood prone area across sub-Saharan Africa (16,25). Previous studies have identified associations between climate, elevation, vegetation, surface water, and malaria or schistosomiasis (26–30). Most of these studies used coarse scale analyses at the district, regional or national level (31–33) while comparatively few investigated the environmental determinants of this co-endemicity at sub-district scale using community level spatial data. Baseline surveys conducted across 21 primary schools in Chikwawa District between 2023 and 2025 demonstrated marked spatial heterogeneity in malaria, UGS and co-infection prevalence with malaria ranging from 0-52% (mean: 10.8%); UGS from 10.2-81.1% (mean 36.5%); and co-infection from 0-21.6% (mean 5.2%) (4,15). Their co-existence across the district raises questions on whether local environmental conditions can explain and predict these contrasting transmission patterns.

This study involved the analysis of data from four repeated cross-sectional school-based surveys of 2,466 school-aged children across Chikwawa District. Participants’ villages were geolocated, allowing environmental characteristics to be quantified at the village level rather than at school locations. Spatial generalized additive models (GAMs) were used to investigate the environmental, demographic, and behavioural factors associated with malaria and UGS while accounting for residual spatial dependence. By identifying community-level determinants of disease risk before irrigation expansion under the SVTP, this study provides baseline evidence to support geographically targeted, integrated surveillance and control of malaria and UGS in southern Malawi.

## Methods

### Study area

The study area is situated within the SVTP phase 1 catchment surrounding the irrigation canal as well as the proposed irrigated farm blocks with a buffer zone of up to 3 kilometres in Chikwawa District. The region suffers from endemic malaria and schistosomiasis and is vulnerable to extreme hydrometeorological events including floods, extreme temperatures and droughts. A comprehensive description of the study area has been provided by Kapolo *et al*. (15) and can be visualized in Fig 3.

### Study design & participants

Data were collected through four repeated cross-sectional school surveys conducted between September 2023 and March 2025 among school aged children in Chikwawa District. Detailed descriptions of participants recruitment, sampling procedures and diagnostic methods have been reported elsewhere (15). In summary, the surveys were conducted in 21 primary schools during the wet (March) and dry (September) seasons, testing school aged children for malaria and schistosomiasis. The participants were asked questions related to risk behaviours, demographic information, location of where they reside and history of malaria and schistosomiasis disease and prevention via a structured questionnaire.

### Malaria, schistosomiasis and demographic data

Malaria and schistosomiasis infections data were obtained from the repeated parasitological cross-sectional surveys in the 21 primary schools. Although, both intestinal and urogenital schistosomiasis infections were tested, the data analyses focused on urogenital schistosomiasis rather than intestinal schistosomiasis as the prevalence of the latter was very low accounting for only 1.9% (15). The results of the infections and questionnaire data were recorded using ODK collect, a mobile electronic data platform. These were exported for further processing and analysis in R software version 4.5.1(34).

### Geolocation of villages

During the cross-sectional surveys at primary schools, each participant was asked the village where they reside. Following the identification of all unique reported village names, field visits were conducted to these locations to collect GPS coordinates, altitude data, and the locations of permanent standing water.

The geolocation of each participant’s village of residence was used to characterise the environmental context in which infection risk may occur. This approach was based on the premise that a substantial proportion of exposure occurs within or near the residential environment. For malaria, transmission predominantly occurs indoors during evening and night-time hours, when individuals are typically at home and asleep (35,36). Similarly, exposure to urogenital schistosomiasis occurs through contact with freshwater during activities that may take place within or close to residential communities (37,38). Linking environmental characteristics to participants’ residential locations therefore provides a closer approximation of the spatial context of individual exposure than assigning environmental conditions based solely on school location, as has been done in previous school-based studies (12,13,16,39).

### Environmental and climatic data acquisition

Unlike individual-level infection data, environmental variables are spatially continuous and therefore need to be assigned to a defined spatial unit, such as village polygons, to enable integration with the epidemiological data. As there are no spatial boundaries (areas/perimeter) for villages in Malawi, villages geolocated as GPS points were used. However, to account for the environment surrounding these villages, a buffer zone of 3 kilometres around each village point was created. Three kilometres was chosen to account for the maximum flight range of *Anopheles* mosquitoes (40–42). The 3km buffer zones were used to compute mean values for continuous environmental data that would be assigned to a corresponding village GPS point.

Publicly accessible satellite imagery was used to derive environmental and climatic covariates, with detailed descriptions provided in Table 1. Normalized Difference Vegetation Index (NDVI) values were extracted for each village. NDVI acts as an environmental proxy for mosquito habitat suitability (43,44). The NDVI values were extracted as the mean values from a month before the survey date (lagged NDVI) to reflect the actual vegetation environment during exposure to the malaria parasite rather than post-exposure. The one-month lag was chosen to span vector development, parasite sporogony and the human pre-patent period. This approach follows established practice in malaria geospatial studies, where NDVI is averaged over the 30-32 days preceding survey data collection to capture transmission-relevant vegetation conditions (30,45).

**Table 1:** Data sources and their descriptions.

| **Variable** | **Type** | **Spatial/ Temporal Resolution** | **Description** | **Rationale** |
|---|---|---|---|---|
| Malaria | Binary | Individual | Malaria infection status. | Primary outcome |
| Urogenital schistosomiasis | Binary | Individual | Infection status. | Primary outcome |
| Co-infection | Binary | Individual | Concurrent malaria and urogenital schistosomiasis. | Dual burden |
| NDVI | Continuous | 3 km buffer; 1-month lag | Mean Sentinel-2 NDVI within 3 km village buffer. | Vegetation proxy |
| Proportion of surface water | Continuous | 3 km buffer; 1-month lag | Proportion of buffer covered by NDWI-derived water. | Vector habitat |
| Distance to water body | Continuous | Village | Minimum Euclidean distance (km) to NDWI-derived water body. | Vector/snail habitat proximity |
| Dominant land cover | Categorical | 3 km buffer; 1-month lag | Dominant ESA WorldCover class. | Environmental context |
| Building density | Continuous | 3 km buffer; 1-month lag | Buildings/km<sup>2</sup> within buffer. | Settlement intensity |
| Distance to irrigation | Continuous | Village | Euclidean distance (m) to nearest irrigation infrastructure. | Irrigation exposure |
| Distance to health facility | Continuous | Village | Euclidean distance (m) to nearest health facility. | Healthcare access |
| Elevation | Continuous | Village | Elevation (m above sea level). | Environmental gradient |
| Season | Categorical | Survey | Wet (March) or Dry (September). | Seasonality |
| Survey round | Categorical | Survey | Round 1-4. | Temporal heterogeneity |
| Age | Continuous | Individual | Age in years. | Demographic |
| Sex | Binary | Individual | Male/Female. | Demographic |
| Bed net use | Binary | Individual | Reported ITN use. | Protective factor for malaria |
| Water contact | Binary | Individual | Reported contact with water bodies. | Exposure risk for UGS |
| Previous malaria history | Binary | Individual | Self-reported malaria history. | Prior malaria exposure |
| Praziquantel treatment | Binary | Individual | Self-reported PZQ treatment. | Prior UGS treatment |

**Table 2:**
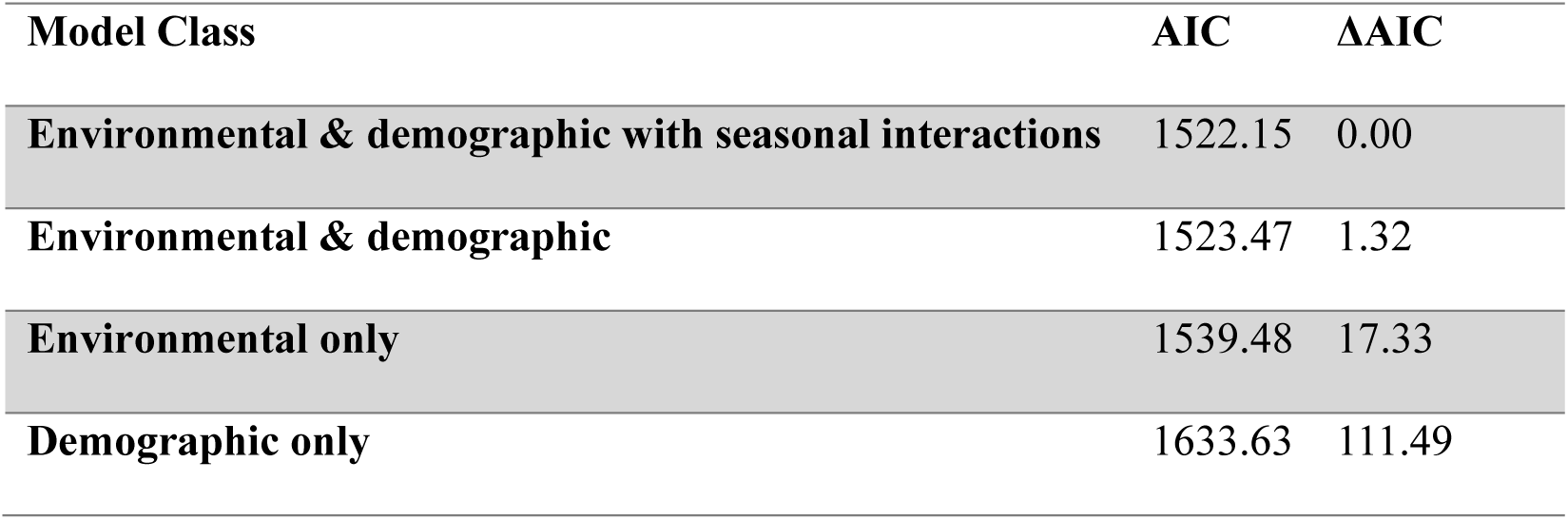
Comparison of best malaria model in each model class.

| **Model Class** | **AIC** | **ΔAIC** |
|---|---|---|
| **Environmental & demographic with seasonal interactions** | 1522.15 | 0.00 |
| **Environmental & demographic** | 1523.47 | 1.32 |
| **Environmental only** | 1539.48 | 17.33 |
| **Demographic only** | 1633.63 | 111.49 |

Similarly, Normalized Difference Water Index (NDWI) values were extracted. Water bodies form an important part as breeding site for vectors (mosquitoes and snails) (46–48). After the extraction, two metrics were computed from the NDWI. The first was the minimum distance from the village centroid to a water body centroid (Distance to water body) and the second was the proportion of village buffer area covered by water. Landcover is another factor that affects both vector habitats and contact with human hosts (6,49,50). The European Space Agency (ESA) classification system for landcover was used which identifies landcover as Tree, Shrub, Grass, Crop, Built, Bare, Snow, Water, Wetland, Mangrove, and Moss (51). From these, dominant land cover per village buffer zone (expressed as a proportion) were calculated.

Building density, proximity to health facilities, and proximity to irrigation infrastructure were also included in the analyses. Building density influences mosquito and host contact and act as a proxy for economic status (52–54) and was computed using WorldPop data (55). Proximity to health facilities impacts health seeking behaviour of people and may affect the pool of infection reservoirs (hosts) within communities (56,57), while proximity to irrigated land enhances exposure to mosquito and snail vectors (6). There were three major irrigation schemes in the study area: Illovo Sugar Estate (20,925 ha), Kasinthula Cane Irrigation Scheme (1,429 ha), and Nkhate Irrigation Scheme (243 ha). Illovo and Kasinthula primarily cultivate sugarcane year-round, while Nkhate, located on the East Bank, mainly cultivates rice and maize. Distances were calculated from each village to the nearest canal edge of these schemes. Village locations from the surveys were combined with locations of health facilities obtained from Ministry of Health (58) and the Euclidean distance from each village to the nearest health facility calculated. Similarly, irrigation infrastructure (canals) was extracted from OpenStreetMap (59) to calculate the distance between each village and the edge of the nearest irrigation infrastructure. To account for seasonality, the season of survey administration (dry vs. wet) was included as a covariate in the models. Although temperature, humidity, and precipitation are important covariates for malaria and urogenital schistosomiasis transmission (60–63), these variables were excluded from this study’s analysis because the study area was relatively small, and their spatial variation was expected to be limited, making it difficult to capture meaningful differences. Table 1 summarises the various data and data sources that were used.

### Data management and exploratory data analysis

Remotely sensed environmental covariates were assigned to participants by linking their reported villages of residence to the village-level GPS database. Records for which residential villages could not be confidently matched, and therefore lacked reliable spatial covariate assignments, were excluded. The final analytical dataset comprised 2,466 participants with successfully linked epidemiological and environmental data.

All data analysis and preparations were done using R version 4.5.1 (34). A series of univariate regression analyses were performed for each of the explanatory variables included in subsequent multivariable models. The main purpose of these univariate models was exploration rather than inferential. These were used to identify non-linear relationships between continuous covariates and malaria/urogenital schistosomiasis risk, assess direction, magnitude of the associations and later to inform decisions on which variables to include in multivariable models. Non-linearity was defined as those with an effective degrees of freedom (EDF) greater than 1.5 (64). Categorical covariates were assessed with univariate logistic regression and likelihood-ratio tests. The results from these univariate analyses were visualized as predicted probabilities across the observed range of each explanatory variable, with corresponding 95% confidence intervals. These exploratory findings guided the structure of multivariable Generalized Additive Models (GAMs).

Generalised Additive Models (GAMs) with a binomial error distribution and logit link function were fitted, incorporating smooth terms for continuous explanatory variables (65). For both infections these variables were age (years), elevation, NDVI, NDWI, distance to health facility, distance to irrigation infrastructure, building density, minimum distance from village to water body and proportion of surface water. GAMs were appropriate as they extend Generalized Linear Models (GLMs) by allowing the relationship between a predictor and the outcome to be modelled using smooth, data driven functions rather than assuming a strict linear effect. This flexibility was important as the relationship between variables and the infection risk were often non-linear from the exploratory analysis. In cases where a continuous variable had very few unique values, a linear term was used instead of a smooth term to avoid unstable spline estimation. Model diagnostics such as EDF and confidence intervals (CI) around fitted effects were examined to ensure the smooth terms were supported by the data. Categorical covariates were included as parametric terms within the GAMs, rather than as smooth terms, and were additionally screened using univariate logistic regression.

### Multivariable Generalized Additive Models

Model selection was done prior to model evaluation to identify the best performing models. Four model classes were initially considered based on study objectives and existing literature; (i) a model containing environmental covariates only, (ii) demographic covariates only, (iii) a combination of environmental and demographic covariates, and (iv) a final model that included interactions in the combined model.

### Model building process

For each model class, an initial full GAM was specified that included all hypothesized and prior-knowledge covariates within that model as shown in the model formulae. Covariate selection within each class was done using a backward elimination method. Covariates were removed one at a time, and reduced models were compared to the full model using Akaike’s Information Criterion (AIC) (65,66). To balance model fit and parsimony, a difference in AIC (ΔAIC) of less than 2 was considered negligible (66). In cases where competing models were within 2 AIC units of the lowest value, the simplest model (the one with fewer parameters) was selected. Otherwise, a covariate was retained in the model if its removal resulted in an increase in AIC of greater than 2, a statistically significant likelihood ratio test (*p*<0.05) or had a strong epidemiological importance such as age and seasonality. This resulted in one best-fitting model for each of the 4 model classes. Relationships of malaria and covariates were explored only in the final best model. Below, the general form of the initial full models for malaria before backward elimination of covariates is presented.

• Model 1: Environmental covariates only model Given by:

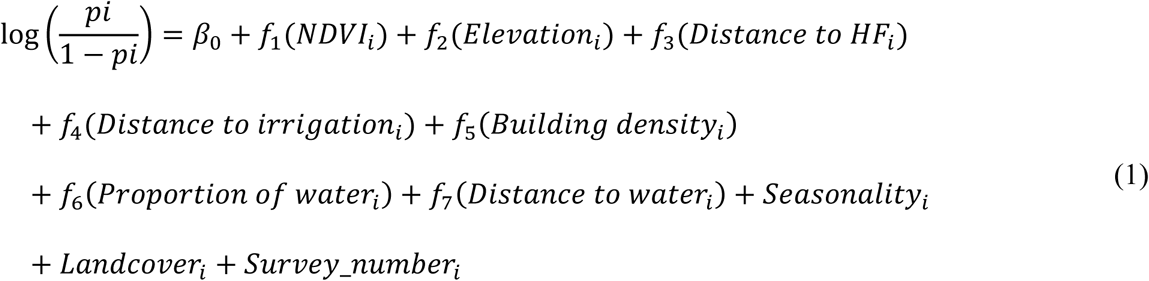

where *p_i_* = Pr(malaria = 1) for observation *i*. The terms seasonality*_i_*, landcover*_i_* and Survey_number*_i_* are categorical variables entered as parametric fixed effects.

• Model 2: Demographic covariates only model:

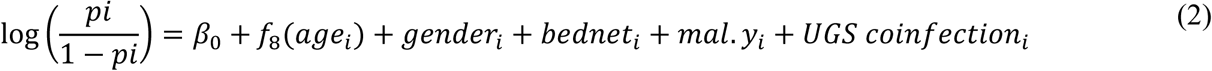

with gender*_i_*, bednet*_i_*, mal.y*_i_* and UGS coinfection*_i_* as categorical predictors.

• Model 3: A combined environmental and demographic model.

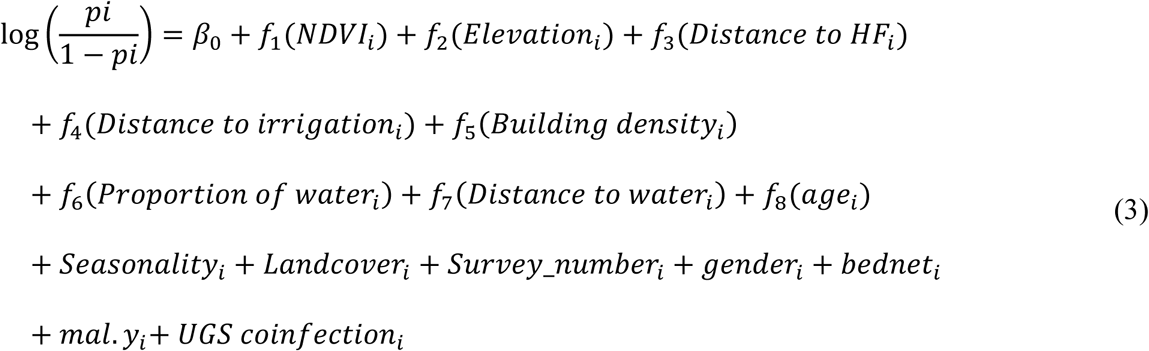

• Model 4: A combined environmental and demographic model with seasonal interactions

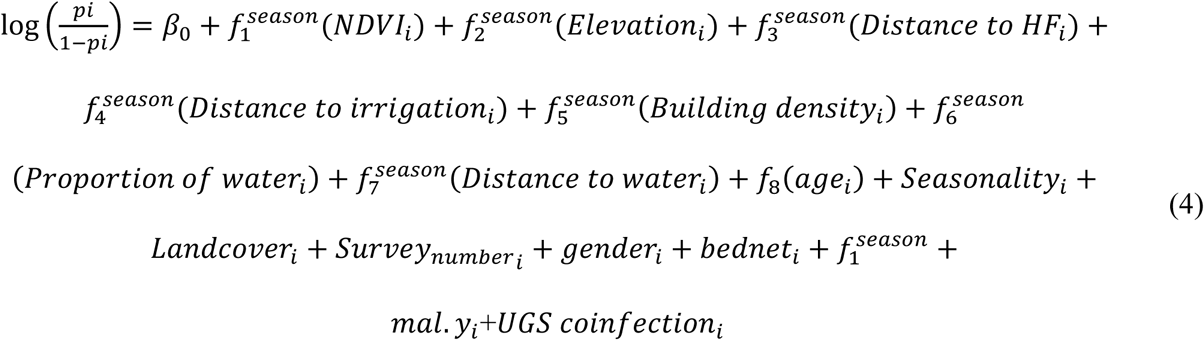

Here each smooth function of a continuous environmental covariate is allowed to vary by season (dry/wet); i.e., *f_j_* ^season^(*x*) represents a separate smooth for each level of the factor seasonality. The term seasonality*_i_* also appears as a parametric main effect. Demographic covariates (age, gender, bed net, mal. y (History of malaria infection), UGS coinfection) are included without interaction with season.

For all models:

All smooth functions *f_j_* were estimated using penalized thin plate regression splines with basis dimensions chosen based on the number of unique values of each covariate (via the *mgcv* package in R) (64). The models were fitted by maximizing the penalized log-likelihood, with smoothing parameters selected by restricted maximum likelihood (REML).

The logit link is assumed to correctly relate the linear predictor to the probability of malaria,

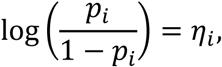

where *η_i_* is the additive predictor comprising smooth and parametric terms.

The response *y_i_* (malaria positive/negative) follows a binomial distribution:

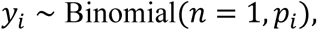

i.e., a Bernoulli distribution. This implies that the variance is *p_i_*(1 − *p_i_*) and that overdispersion is absent unless explicitly modelled

Modelling for urogenital schistosomiasis followed the same classes with some differences. The Environmental model class remained the same as that of malaria, but the Demographic model class had age, gender, history of water contact, previous praziquantel treatment and malaria co-infection. Bed net ownership and co-infection with UGS (replaced with malaria co-infection) were removed as they only applied for malaria modelling. These changes were also reflected in the combined model class and combined with seasonal interaction model classes for urogenital schistosomiasis.

Model performance and calibration were evaluated using 10 repeats of stratified five-fold cross-validation, implemented separately for each outcome. This procedure was applied consistently to the malaria and urogenital schistosomiasis models. For each repeat, the dataset was partitioned into five approximately equal folds, stratified by age group and survey round to maintain balanced representation across training and assessment sets, with each fold serving once as the held-out set. For each held-out fold, model predictions were used to calculate three complementary performance metrics: the Area Under the Receiver Operating Characteristic Curve (AUC-ROC), quantifying discrimination; log loss, assessing probabilistic accuracy; and binomial deviance, reflecting overall model fit (67). Cross-validated metric distributions were summarised using the median and interquartile range (IQR) across the repeated held-out assessments. Calibration was assessed using observed-versus-predicted plots, in which pooled out-of-fold predictions were grouped into ten equal-frequency bins; the mean predicted probability within each bin was plotted against the observed outcome prevalence, with a 45° reference line representing perfect calibration.

### Spatial modelling

The previous step was to fit the non-spatial models to quantify associations between malaria risk and environmental and demographic factors without explicitly considering the geographical location of the surveyed individuals. To assess whether malaria risk showed residual spatial variation beyond that explained by the measured covariates, a two-dimensional spatial smooth of longitude and latitude, fitted using a Gaussian process basis *(bs = "gp"*, (*k* = 20)), was added to the baseline model. The spatial model was compared with the best-fitting non-spatial model using AIC. For instance, the Environmental and Demographics malaria model class now becomes:

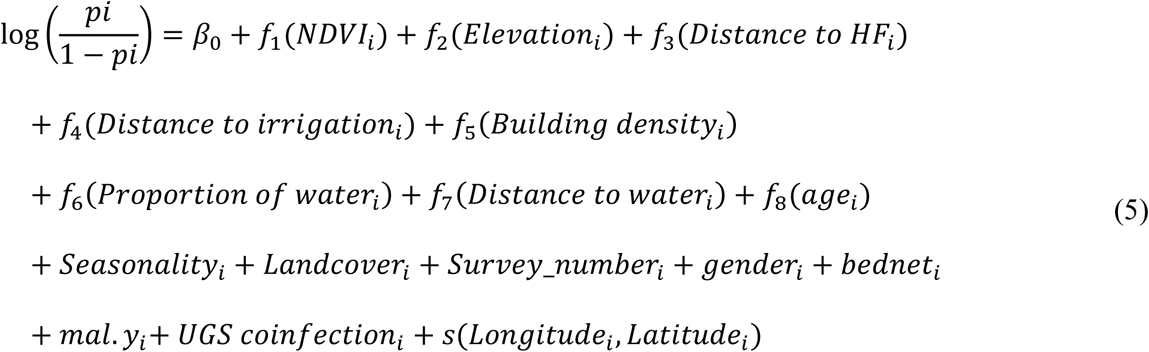

*Where: p_i_*is the probability of malaria infection for individual *i*, *β*_0_is the model intercept, and *f_j_*(⋅) represent smooth functions estimated for the continuous environmental, spatial and demographic predictors. The terms *Seasonality*, *Landcover*, *Survey_number*, *gender*, *bednet*, *mal.y* and *UGS coinfection* represent categorical or binary covariates included as linear parametric effects. *s*(Longitude*_i_*, Latitude*_i_*) represents a two-dimensional spatial smooth of geographic coordinates, fitted using a Gaussian process basis *(bs = "gp"*) with a basis dimension of *k* = 20, to account for residual spatial variation in malaria risk.

### Ethical considerations

This study is a secondary analysis of data collected in a school-based survey of malaria and urogenital schistosomiasis in Chikwawa District, Malawi, conducted over four rounds between September 2023 and March 2025 (4). The survey was approved by the College of Medicine Research Ethics Committee (P.03/23/4041) and the Liverpool School of Tropical Medicine Research Ethics Committee (22–039), including amendments covering all survey rounds. Written informed consent was obtained from the parents or legal guardians of all participating children before enrolment in each round following College of Medicine Research Ethics Committee and Malawi Liverpool Wellcome Research Programme Clinical Research Support Unit guidelines. Parents unable to write provided a thumbprint, witnessed by an independent literate person. Parents and guardians were informed about the study objectives, procedures, potential risks and benefits before providing consent. Children gave assent appropriate to their age. No waiver of consent was requested or granted. The approved protocols and consent process covered the use of survey data for research analyses such as this one. The authors had access to identifiable data during data collection; the dataset used for this analysis was de-identified before analysis, and participant locations were assigned at village level only.

## Results

### Exploratory results

A total of 2,466 school-aged children (8-12 years) from 21 primary schools and 219 villages were included. Malaria prevalence was 10.6% (262/2,466; 95% CI: 9.5-11.9%), urogenital schistosomiasis (UGS) prevalence was 35.5% (876/2,466; 95% CI: 33.7-37.4%), and co-infection prevalence was 5.4% (132/2,466; 95% CI: 4.5-6.3%). The relationship between all covariates with the outcome (malaria and urogenital schistosomiasis) were explored. Univariate GAMs indicated predominantly non-linear associations between continuous covariates and both outcomes (Supplementary S1 Fig – S2 Fig). For malaria, NDVI, building density, proportion of water, distance to health facility, and minimum distance to water showed significant non-linear associations (EDF= 2.77–5.71; all p ≤ 0.001). Malaria probability showed a bimodal association with NDVI and peaked at intermediate building density (approximately 80-100 buildings/km²), while increasing with age and distance to irrigation infrastructure, both of which showed approximately linear associations (EDF = 1.00). Elevation showed no clear association (EDF = 2.72, p = 0.121). For UGS, NDVI, elevation, distance to irrigation infrastructure, proportion of water, and minimum distance to water showed significant non-linear associations (EDF, 3.72–7.58; all p < 0.001). UGS probability increased with age, with a weaker increase at older ages (EDF = 1.62, p < 0.001), but showed little evidence of association with distance to health facility (EDF = 1.00, p = 0.424) or building density (EDF = 2.19, p = 0.061). Malaria was associated with UGS (p < 0.001), while UGS was associated with gender (p = 0.005) and water contact (p < 0.001). These non-linear associations supported the use of GAMs with spline terms for continuous covariates in the subsequent multivariable analysis.

### Model selection for malaria

Following exploratory data analysis, the associations between candidate environmental, demographic, and spatial covariates and malaria infection were assessed, with malaria infection specified as the response variable. Models were grouped into four classes; a. environmental covariates only b. demographic factors only, c. combining environmental and demographic factors and lastly d. combining environmental and demographic factors with seasonal interactions. Following the backward elimination method, the best performing model in each class was selected and compared with the rest of the classes. Table 2 shows the comparison of the best model in each class.

The models were ranked using AIC (68,69), where lower values represent a better model. The environmental and demographic model including seasonal interactions had the lowest AIC (1522.15); however, the environmental and demographic model without seasonal interactions had an almost identical AIC and was selected. Adding seasonal interaction terms resulted in only a small improvement in model fit (ΔAIC = 1.32), which was considered insufficient to justify the additional model complexity. Therefore, the more parsimonious model without seasonal interactions was retained.

### Important covariates in the best model

After performing backward elimination to remove covariates in the chosen model, the following remained as significant contributors to malaria risk: elevation, distance to health facility, distance to irrigation infrastructure, proportion of water, age and being co-infected with urogenital schistosomiasis. Detailed model results are presented in Supplementary S1 Table.

### Model Evaluation

The models were assessed for discrimination using AUC via a stratified fivefold cross-validation process, Fig 1 shows how well the models were able to discriminate.

**Fig 1.**
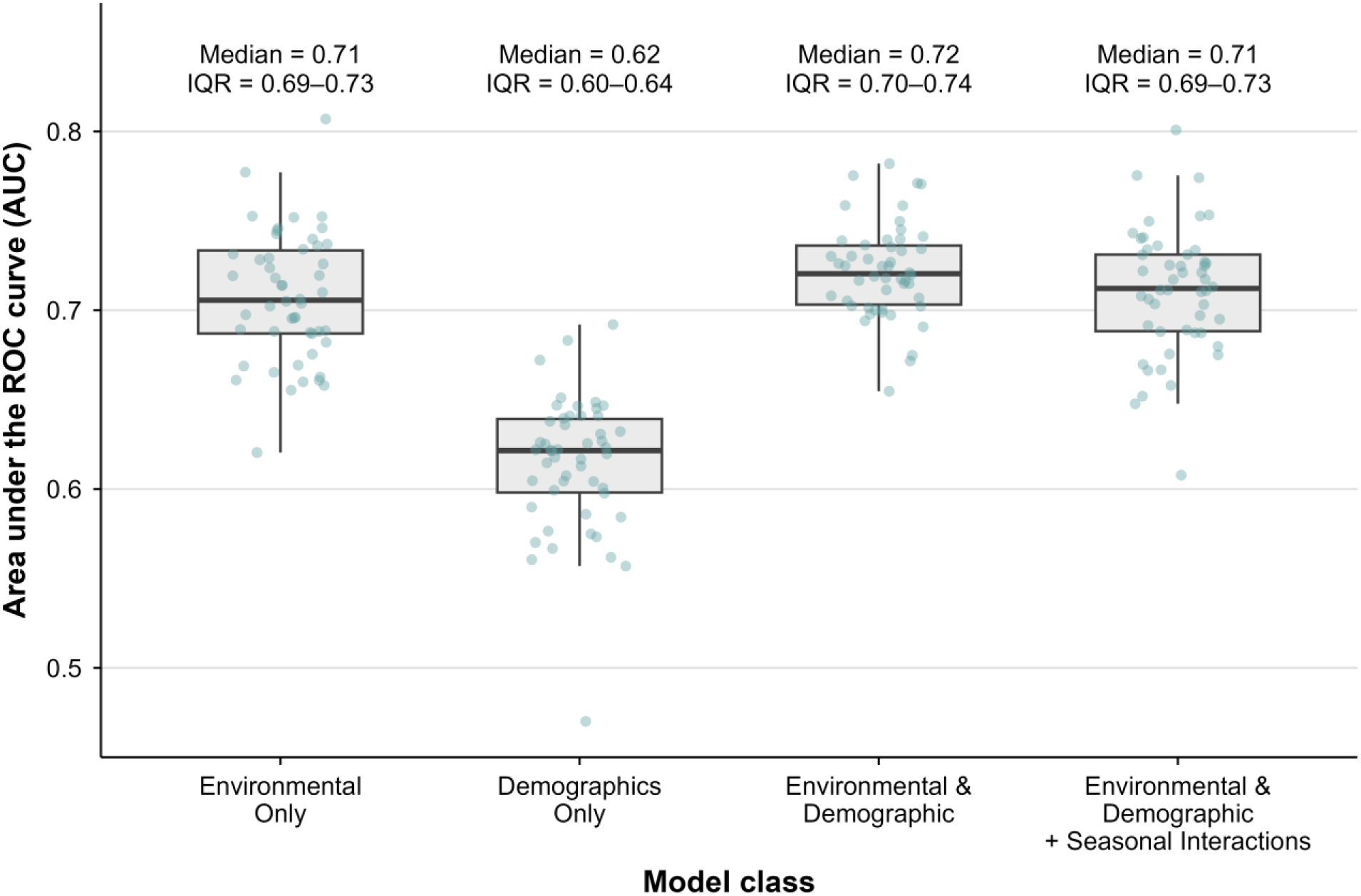
Boxplots showing discrimination of malaria GAMs assessed using repeated stratified five-fold cross-validation. Boxes represent the interquartile range, horizontal lines indicate median AUC, and points represent AUC values from individual held-out cross-validation assessments.

Fig 1 shows that the environmental and demographic model had the highest median discrimination (AUC 0.72, IQR 0.70-0.74). The environmental-only model showed similar discrimination (median AUC 0.71, IQR 0.69-0.73), whereas the demographic-only model had lower discrimination (median AUC 0.62, IQR 0.60-0.64). Incorporating seasonal interaction terms did not improve discrimination relative to the environmental and demographic model, with a median AUC of 0.71 (IQR 0.69-0.73). Calibration plots showed broadly similar agreement between predicted probabilities and observed prevalence across models (S3 Fig). Taken together with model fit and parsimony, these results supported retention of the environmental and demographic model for subsequent analysis.

### Spatial modelling

Following the comparison of the four classes of GAMs, a spatial term was added to the best performing GAM, creating a spatial GAM. The performance of the best non-spatial GAM was compared with the spatial GAM. The spatial GAM had an AIC of 1520.36 compared with 1523.47 for the non-spatial GAM. The spatial GAM performed better and showed a better calibration (S4 Fig) than the non-spatial model and thus the former was fitted on the data. Table 3 summarises the results of the spatial GAM model.

**Table 3:** Results of spatial GAM for malaria depicting each term and significance. Note: Smooth terms are summarised using effective degrees of freedom (EDF), approximate chi-squared (Chi.sq) statistics and p-values. Coefficient estimates, odds ratios (ORs) and z-values are not reported for smooth terms because their effects are represented by smooth functions rather than single coefficients. Parametric terms are reported using coefficient estimates, ORs, 95% confidence intervals (CIs) and p-values, where applicable. Longitude, Latitude is a Gaussian process spatial smooth.

| ***Term*** | ***Type*** | ***EDF*** | ***Chi.sq*** | ***Estimate*** | ***OR*** | ***p_value*** |
|---|---|---|---|---|---|---|
| *Elevation* | Smooth | 1.00 | 7.48 | — | — | 0.006 |
| *Distance to health facility* | Smooth | 1.00 | 1.49 | — | — | 0.222 |
| *Distance to irrigation infrastructure* | Smooth | 1.00 | 0.03 | — | — | 0.877 |
| *Proportion of water* | Smooth | 1.00 | 4.63 | — | — | 0.031 |
| *Age* | Smooth | 1.00 | 10.83 | — | — | 0.001 |
| *Longitude, Latitude* | Spatial smooth | 6.22 | 25.17 | — | — | 0.001 |
| *UGS infection* | parametric | — | — | 0.42 | 1.53 (1.16-2.01) | 0.003 |

Partial effects of the smooth terms were plotted to characterise the direction and functional form of their associations with malaria infection. Fig 2 displays these relationships.

**Fig 2:**
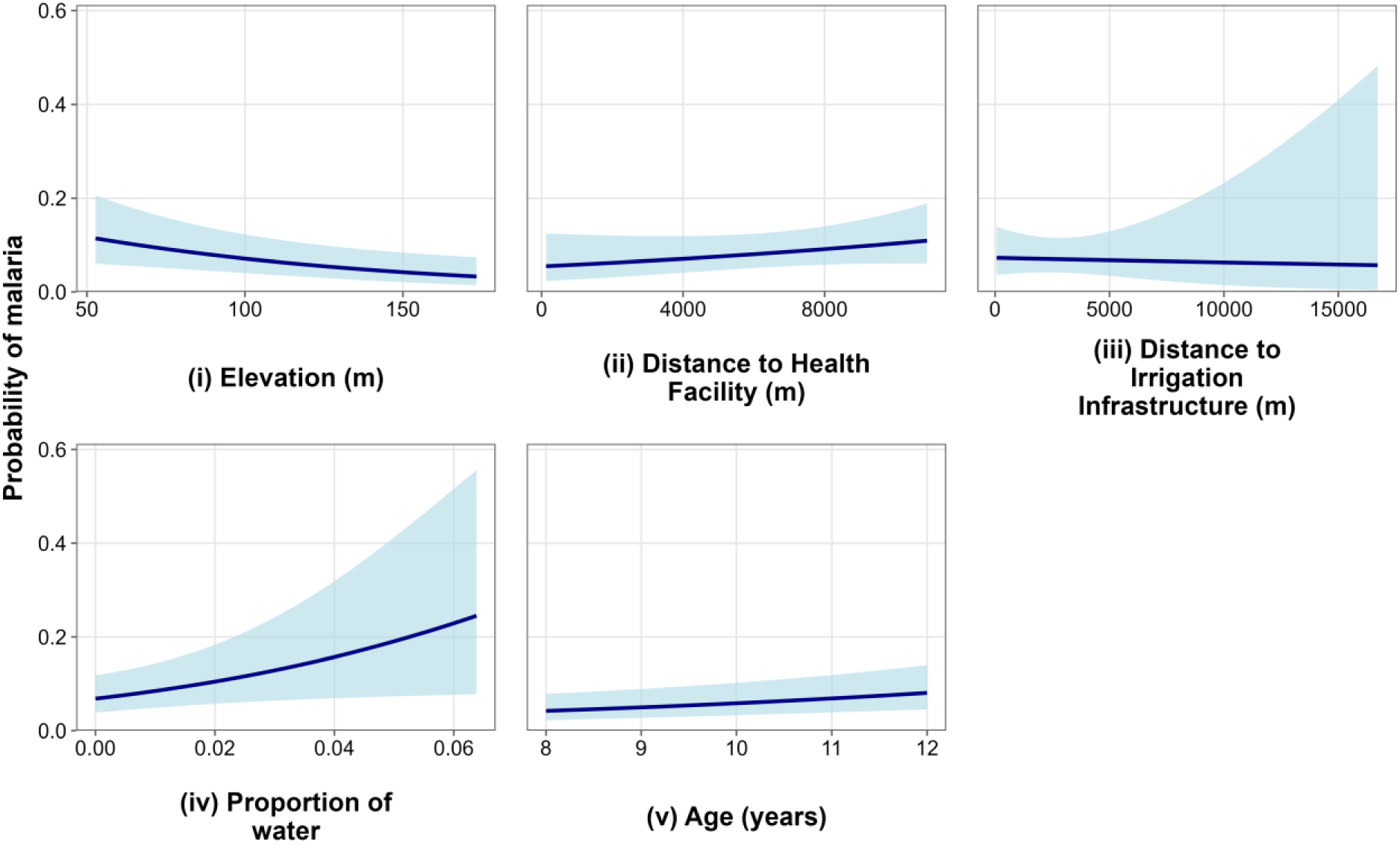
Smooth terms plots for malaria spatial GAM

### The most important risk factors for malaria after accounting for spatial effects

After accounting for spatial heterogeneity, elevation, the proportion of surface water surrounding communities, age, and co-infection with urogenital schistosomiasis (UGS) were significantly associated with malaria risk. Elevation was inversely associated with malaria risk (EDF = 1.00, χ² = 7.48, p = 0.006), with the predicted probability of malaria decreasing as elevation increased (Fig. 2). The proportion of surface water was positively associated with malaria risk (EDF = 1.00, χ² = 4.63, p = 0.031), with higher proportions of surface water associated with higher predicted malaria probabilities. However, uncertainty increased at the upper end of the observed range of surface water proportions. Age was also significantly associated with malaria risk (EDF = 1.00, χ² = 10.83, p = 0.001), with predicted malaria probability increasing with age. Participants with UGS had 53% higher odds of malaria infection than those without UGS (OR = 1.53, p = 0.003). Distance to the nearest health facility (p = 0.222) and distance to irrigation infrastructure (p = 0.877) were not significantly associated with malaria risk after adjustment for the other covariates and spatial effects. All significant smooth covariates had an EDF of approximately 1, indicating that their estimated relationships were approximately linear. The spatial smooth, s (Longitude, Latitude), remained statistically significant (EDF = 6.22, χ² = 25.17, p = 0.001), indicating residual spatial variation in malaria risk after accounting for the measured covariates.

### Spatial malaria risk and uncertainty

To understand the spatial distribution of malaria risk over the study area, the continuous spatial smooth model was used to map the risk (Fig 3) and uncertainty (S5 Fig).

There was a markedly heterogeneity of malaria risk ranging from 2% to 42% across the study area. The highest predicted risk (red-orange) was concentrated in the western areas around Kakoma Health Center and the areas between Kampomo and Vimvi. The risk declined towards east and north-east with the lowest predicted risk (blue-purple) observed across the Illovo irrigation estate and surrounding areas towards Bereu, Lengwe and the villages to the east. There were also some pockets of elevated malaria risk for example in the far northeast near Chikwawa RC and east of Dyeratu and Mandrade. Pockets of lower risk areas were also observed in higher risk areas such as those around Mavuwa and the village east of Mandrade where two pockets of lower and higher risk areas exist side by side. When predicted risk from covariates only was compared with the spatial smooth term alone, the spatial smooth term alone shows a distinct southwest-to-northeast gradient. There was a strong, unexplained spatial clustering of higher risk in the southwest and lower risk in the northeast that is not accounted for by current covariates.

### Urogenital schistosomiasis GAM performances

The same modelling framework was applied to urogenital schistosomiasis, with modifications to selected demographic covariates as described in the Methods section. The best performing model was selected and compared with the rest of the classes. Table 4 shows the comparison of the best model in each class:

**Table 4:**
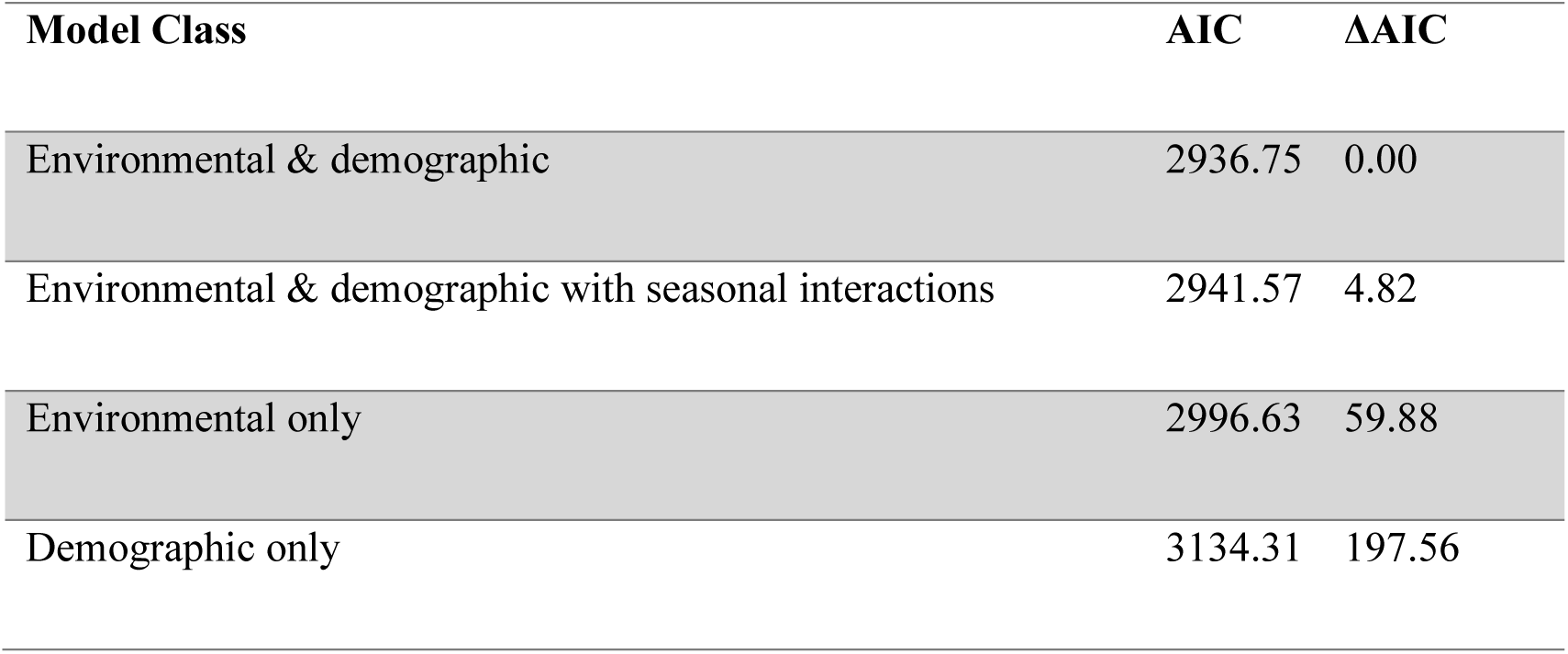
Comparison of best UGS model in each model class.

| **Model Class** | **AIC** | **ΔAIC** |
|---|---|---|
| Environmental & demographic | 2936.75 | 0.00 |
| Environmental & demographic with seasonal interactions | 2941.57 | 4.82 |
| Environmental only | 2996.63 | 59.88 |
| Demographic only | 3134.31 | 197.56 |

The best performing model was the environmental and demographic model with the lowest AIC of 2936.75. Adding seasonal interactions to this model did not improve the performance relative to the environmental and demographics only model. Again, for UGS, the model with demographic factors only performed the worst.

### Important covariates in the best model of each class

After backward elimination, the best model had the following as significant contributors risk factors for urogenital schistosomiasis: NDVI, elevation, distance to health facility, distance to irrigation infrastructure, building density, proportion of water, minimum distance to water, age, gender, water contact and malaria infection. Detailed model results are presented in Supplementary S2 Table.

Fig 4 shows the discrimination of the four candidate UGS models assessed using repeated cross-validation. The environmental and demographic model had the highest median discrimination (AUC 0.69, IQR 0.68-0.71), while the demographic-only model showed the lowest discrimination (AUC 0.61, IQR 0.59-0.62). The environmental-only model had a median AUC of 0.68 (IQR 0.66-0.68), and adding seasonal interaction terms did not improve discrimination (median AUC 0.69, IQR 0.67-0.70). Although the seasonal-interaction model showed closer calibration at higher predicted probabilities (S6 Fig), this did not translate into improved discrimination or sufficient overall benefit to justify the additional complexity. The environmental and demographic model was therefore retained as the final model.

**Fig 3:**
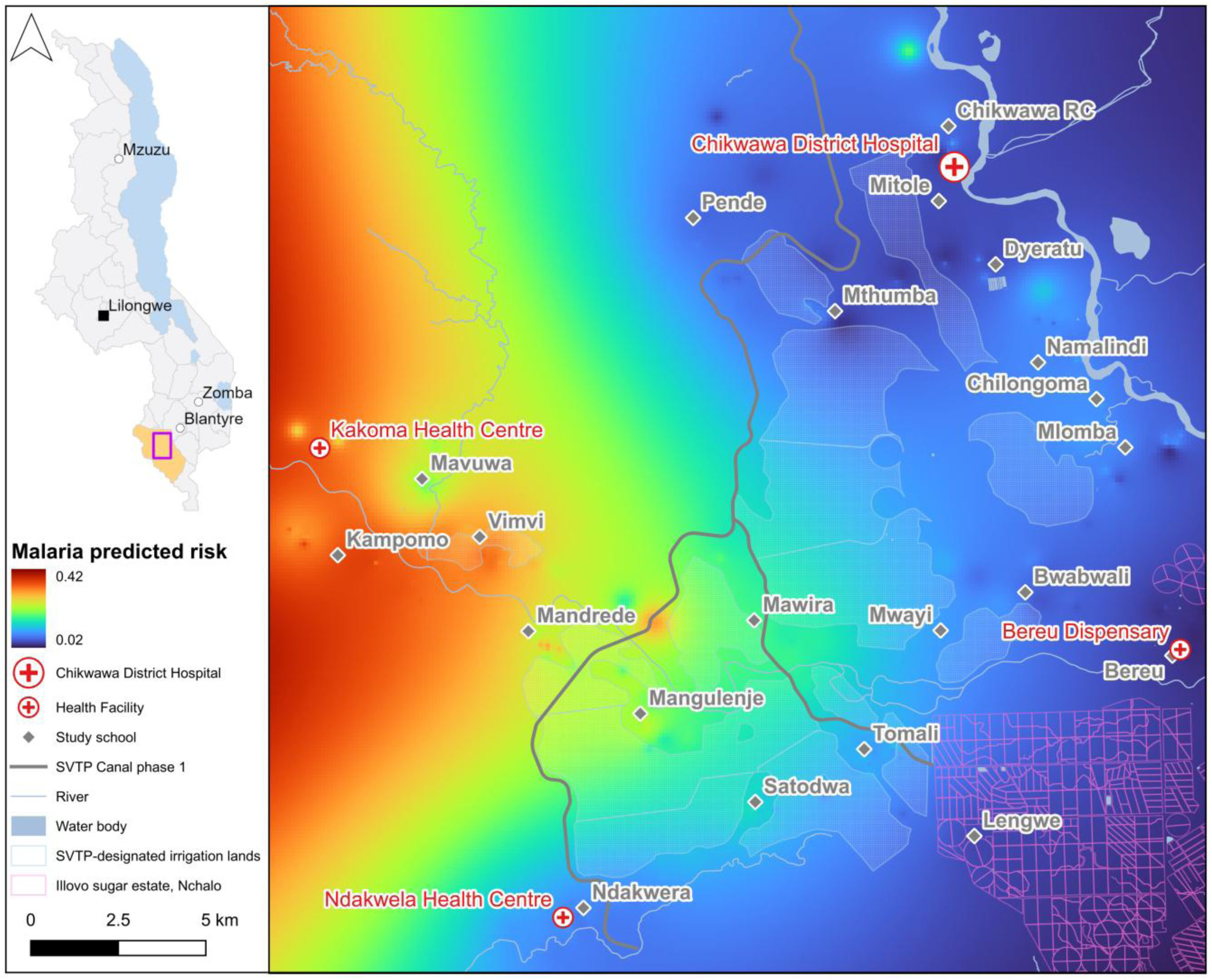
Predicted malaria risk surface across Chikwawa, generated from the spatial GAM assuming urogenital schistosomiasis co-infection, age held at its mean, and all continuous environmental covariates interpolated across a regular prediction grid.

**Fig 4.**
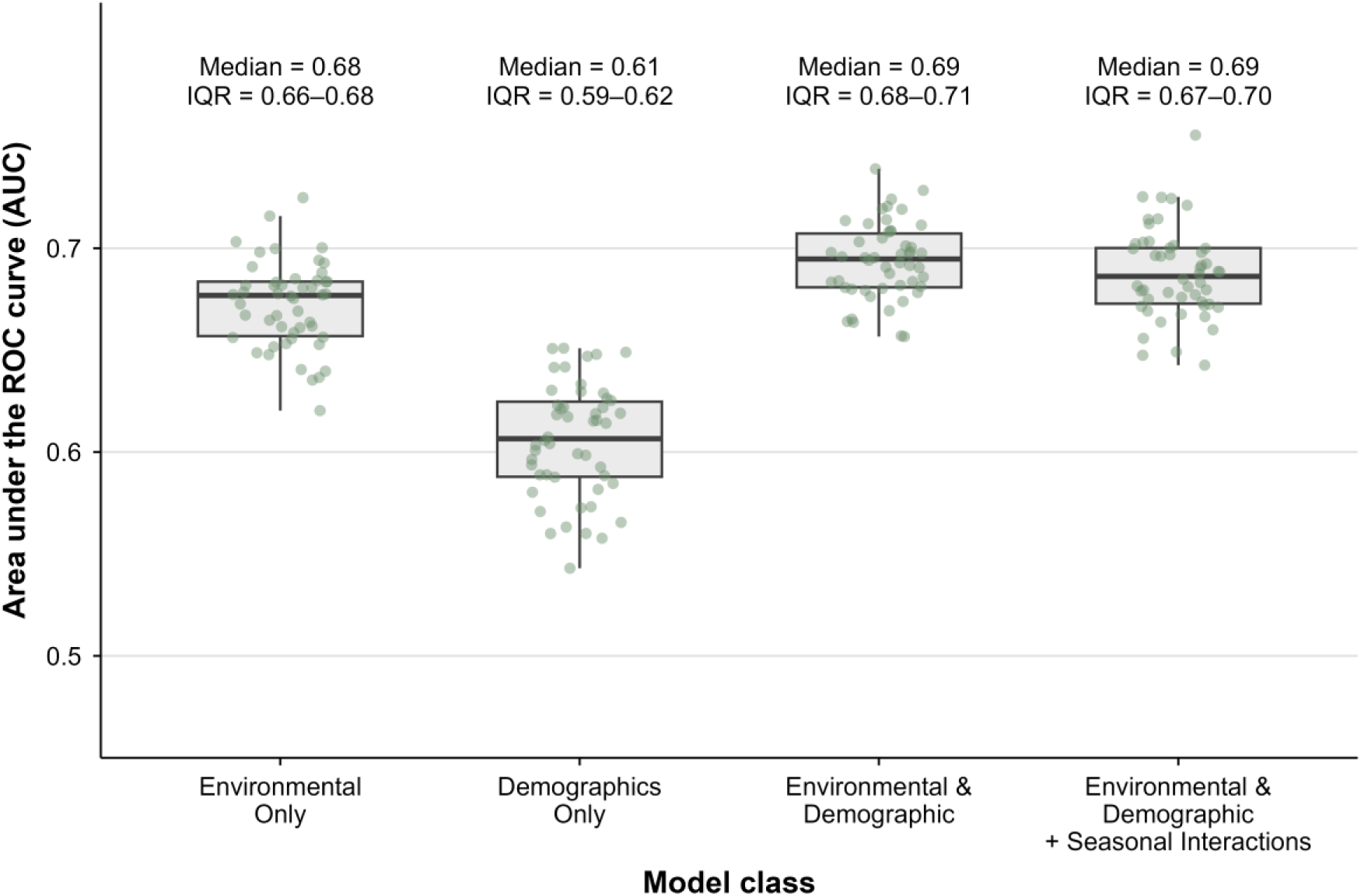
Boxplots showing discrimination of urogenital schistosomiasis GAMs assessed using repeated stratified five-fold cross-validation. Boxes represent the interquartile range, horizontal lines indicate median AUC, and points represent AUC values from individual held-out cross-validation assessments.

### Spatial GAMS for urogenital schistosomiasis

A spatial term was subsequently added to the environmental and demographic model to account for spatial structure and assess its contribution to model fit, resulting in a spatial GAM. The spatial GAM had an AIC of 2907.5 outperforming the non-spatial GAM which had 2936.7. This means the risk of urogenital schistosomiasis is spatially clustered beyond the measured demographic and environmental covariates (Interpolated environmental covariates can be seen in S7 Fig for UGS and S8 Fig for malaria). Table 5 shows the results of the fitted spatial model:

**Table 5:** Results of spatial GAM for UGS depicting each term and significance. Note: Smooth terms are summarised using effective degrees of freedom (EDF), approximate chi-squared (Chi.sq) statistics and p-values. Coefficient estimates, odds ratios (ORs) and z-values are not reported for smooth terms because their effects are represented by smooth functions rather than single coefficients. Parametric terms are reported using coefficient estimates, ORs, 95% confidence intervals (CIs) and p-values, where applicable. Longitude, Latitude is a Gaussian process spatial smooth.

| *Term* | *Type* | *EDF* | *Chi.sq* | *Estimate* | *OR* | *p_value* |
|---|---|---|---|---|---|---|
| *NDVI* | Smooth | 1.00 | 2.73 | — | — | 0.101 |
| *Elevation* | Smooth | 1.70 | 1.30 | — | — | 0.545 |
| *Distance to health facility* | Smooth | 3.60 | 16.36 | — | — | 0.002 |
| *Distance to irrigation infrastructure* | Smooth | 3.71 | 17.05 | — | — | 0.001 |
| *Building density* | Smooth | 1.00 | 2.29 | — | — | 0.130 |
| *Proportion of water* | Smooth | 2.86 | 10.43 | — | — | 0.015 |
| *Minimum distance to water* | Smooth | 1.25 | 8.38 | — | — | 0.023 |
| *Age* | Smooth | 1.83 | 15.47 | — | — | 0.001 |
| *Longitude, Latitude* | Spatial smooth | 9.87 | 63.83 | — | — | <0.001 |
| *Male* | parametric | — | — | 0.23 | 1.26 (1.05-1.50) | 0.013 |
| *Water contact* | parametric | — | — | 0.43 | 1.54 (1.27-1.88) | <0.001 |
| *Malaria infection* | parametric | — | — | 0.40 | 1.49 (1.11-1.99) | 0.007 |

The partial effects to determine the direction and nature of the relationship between these covariates with urogenital schistosomiasis risk are presented in Fig 5.

**Fig 5:**
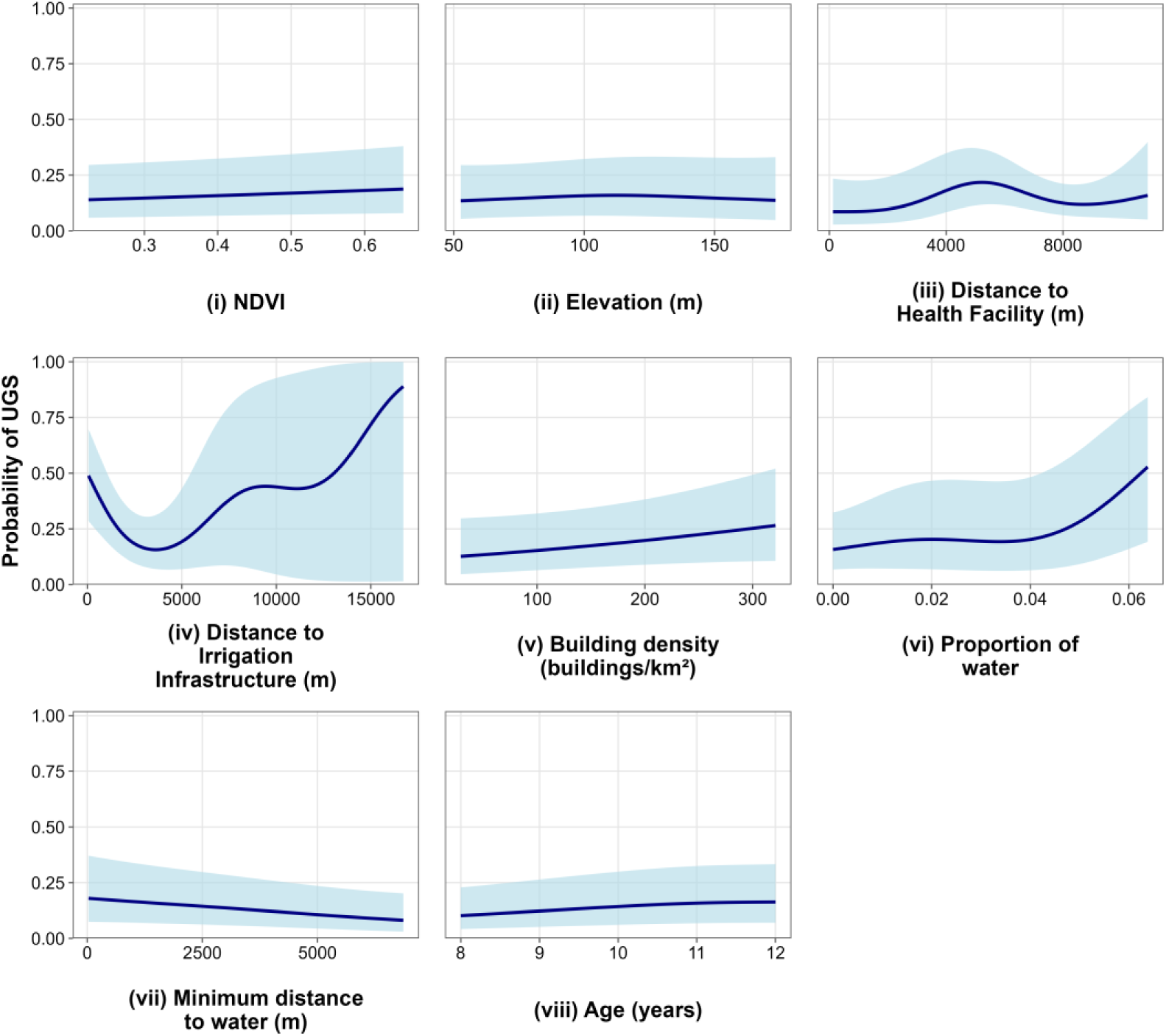
Smooth terms plots for UGS spatial GAM

### Urogenital schistosomiasis risk factors after accounting for spatial effects

After accounting for spatial variation using a spatial smooth, distance to irrigation infrastructure was significantly associated with UGS risk (EDF = 3.71, χ² = 17.05, p = 0.001). The estimated relationship was nonlinear, with predicted probability initially decreasing with distance before increasing at greater distances. However, the confidence intervals widened substantially beyond approximately 10,000 m, indicating considerable uncertainty in this part of the exposure range (Fig. 5). Distance to health facilities was also significantly associated with UGS risk (EDF = 3.60, χ² = 16.36, p = 0.002). Although the estimated smooth suggested a nonlinear relationship, the wide confidence intervals, particularly at greater distances, indicate uncertainty in the shape and magnitude of the association (Fig. 5). The proportion of surface water surrounding communities was significantly associated with UGS risk in a nonlinear manner (EDF = 2.86, χ² = 10.43, p = 0.015), with predicted probability increasing at higher proportions of surface water. Minimum distance to water was also significantly associated with UGS risk (EDF = 1.26, χ² = 8.38, p = 0.023), with predicted probability generally decreasing as distance increased. Elevation (p = 0.545), building density (p = 0.130), and NDVI (p = 0.101) were not significantly associated with UGS after adjustment for the other covariates. Among the parametric terms, water contact, malaria co-infection, and male sex were associated with 54%, 49%, and 26% higher odds of UGS, respectively.

### Spatial UGS risk and uncertainty

To understand the spatial distribution of UGS risk over the study area, the continuous spatial smooth model was used to map the risk (Fig 6) and uncertainty (S9 Fig).

**Fig 6.**
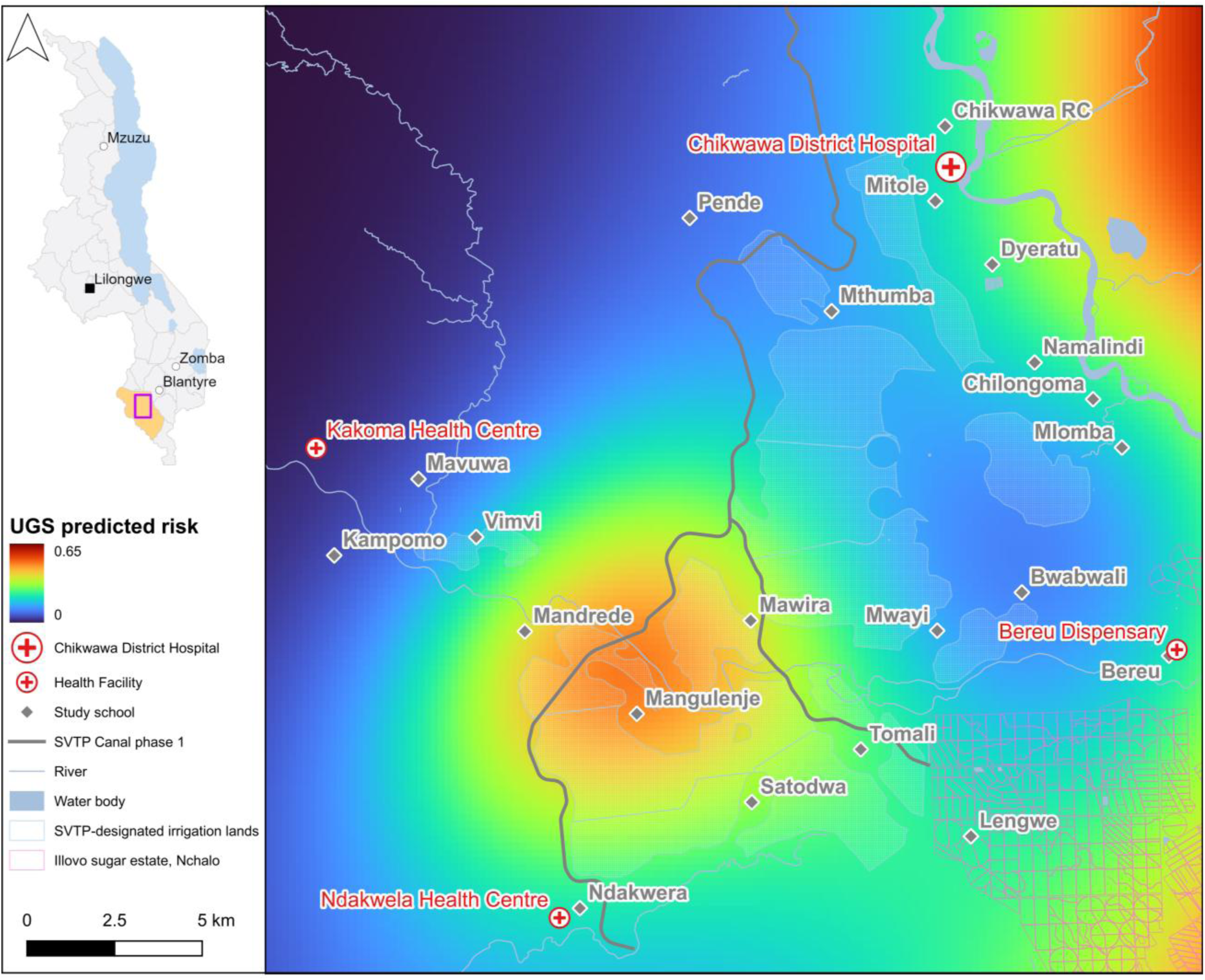
Predicted UGS risk surface across Chikwawa District, generated from the spatial GAM assuming malaria co-infection, age held at its mean, and all continuous environmental covariates interpolated across a regular prediction grid.

The predicted risk of UGS ranged from 0% to 65% across the study area. The highest (red - orange) predicted risk was concentrated around the areas around Mangulenje and Mandrede. A secondary hotspot of elevated risk was apparent in the far northeast, around Chikwawa RC and extending southward towards Mitole and Dyeratu. Risk was low across the northern central areas (Pende, Mthumba) and the western communities (Kampomo, Vimvi and Mavuwa) which carried highest predicted maria risk. The southeastern part of Illovo sugar estate and surrounding villages (Lengwe, Tomali and Satodwa) displayed moderate to high UGS risk; these areas are in proximity to extensive irrigation infrastructure. There were still strong localised environmental determinants that remained unmeasured after accounting for the fixed covariates (EDF=9.869, χ² = 63.826, p <0.001). Notably, several environmental associations remained significant after accounting for this spatial structure, suggesting that the observed UGS patterns were not fully explained by spatial location alone. In contrast to the final malaria model, which retained predominantly linear effects, the UGS model showed non-linear relationships for most significant continuous covariates.

## Discussion

### Overview

This study was conducted with the primary aim of determining and quantifying the environmental and demographic determinants dictating sub-district spatial and temporal variation in malaria and urogenital schistosomiasis infections within Chikwawa District, Malawi. A total of 2,466 individual records were included from four school-based prevalence surveys of malaria and urogenital schistosomiasis conducted between September 2023 and March 2025. Unlike previous school-based studies that have characterised environmental exposures using the surroundings of schools as a proxy for participants’ residential environments (12,13,16,39), this study geolocated participants’ communities of residence, allowing environmental exposures to be characterised at the community (sub-district) level. This approach is important because children are more likely to be exposed to infection in and around their homes and communities, where environmental conditions such as surface water, vegetation, land use and proximity to irrigation areas can influence transmission risk. Using school locations as a proxy may therefore misclassify the environmental conditions experienced by children in their residential settings, particularly when children travel considerable distances between their homes and schools. By linking exposures to communities of residence, this study more directly relates environmental conditions to the locations where children live and are likely to experience relevant transmission risks. A systematic, multi-stage Generalized Additive Modelling (GAM) framework was then applied to examine the relationships between these exposures and disease outcomes.

Covariates were initially partitioned into four distinct model classes: environmental, demographic, combined environmental-demographic, and combined models incorporating seasonal interactions. This allowed for the isolation of the best-performing model structures within each class. To account for residual spatial variation in vector and intermediate-host ecology not captured by fixed environmental effects, a bivariate spatial smooth term was incorporated into the optimal models. For both parasitic infections, the spatial GAMs demonstrably performed better than the non-spatial GAMs, confirming that accounting for localized spatial dependency is important for accurate epidemiological inference at sub-district scales. By leveraging these spatial GAMs, this study successfully characterised complex, non-linear relationships, identified significant predictors, and generated high resolution risk surface maps that expose distinct, spatially heterogenous transmission hotspots across the study area.

When evaluating malaria transmission dynamics, the spatial GAM identified associations between malaria infection and elevation, the proportion of surface water bodies, participant age, and co-infection with urogenital schistosomiasis. These findings indicate that variation in malaria risk was associated with these measured characteristics but should not be interpreted as evidence that they are direct causes of infection. Some may act as proxies for underlying environmental, behavioural, or transmission processes that were not directly captured by the covariates included in the model. The mapped spatial effects revealed a broad west-east gradient in malaria risk, with higher predicted risk in the western areas around Kakoma Health Centre and between Kampomo and Vimvi, and lower risk towards the east. As this pattern was captured by the spatial smooth, it may reflect unmeasured spatially structured factors, including differences in urbanisation, access to health facilities, and socioeconomic conditions. The eastern areas are characterised by the large Illovo sugar plantation, a major road, shire river and several urban centres distributed along this corridor, whereas the western areas are more rural and relatively distant from major roads and health facilities. These spatial differences may contribute to the observed west-east gradient in malaria risk. In contrast, isolated areas of elevated risk in the northeastern corridor near Chikwawa RC Primary School and east of Dyeratu and Mandrede were associated with the measured covariates rather than the spatial smooth. Together, these patterns highlight sub-district spatial heterogeneity in malaria risk and the importance of considering local ecological and environmental contexts in transmission dynamics.

Conversely, UGS risk was associated with a broader set of environmental, demographic, and behavioural factors, including distance to irrigation infrastructure, distance to health facilities, surface water, proximity to water bodies, age, male sex, water contact, and malaria infection. Several continuous predictors showed non-linear associations, and these relationships remained significant after accounting for substantial residual spatial variation, indicating that both measured covariates and unmeasured spatial processes contributed to the observed UGS distribution. UGS risk was concentrated around Mangulenje and Mandrede, with additional elevated-risk areas extending towards Mitole and Dyeratu, contrasting with the main malaria hotspot in the western low-elevation corridor. This spatial divergence, consistent with the heterogeneous burdens observed across schools in previous surveys (4,15), highlights how district-level co-endemicity can mask distinct sub-district patterns of transmission.

A strong association in both directions was identified across both models. Active UGS co-infection was associated with a 1.53-fold increase in the odds of concurrent malaria infection, while the UGS model reciprocally confirmed 1.49-fold elevated odds of UGS among malaria-positive individuals. These findings align with emerging longitudinal evidence from West Africa: a cohort study in rural Burkina Faso found that active *S. haematobium* infection at baseline was significantly associated with increased risk of *P. falciparum* parasitaemia at subsequent surveys (70). The mechanistic basis for this reciprocal susceptibility is increasingly well characterised (71,72). The individual-level co-infection risk demonstrated here, combined with the spatial heterogeneity of their primary transmission hotspots, suggests that integrated screening whereby individuals presenting with malaria are routinely assessed for UGS, and vice versa is biologically justified and should be operationalised within district health facilities

### Spatial and temporal scale of environmental determinants

Differences between this study findings and those from broader-scale models highlight the importance of the spatial and temporal scale at which environmental determinants are measured. Previous national and regional studies in Malawi have linked malaria risk to broad-scale rainfall, temperature and NDVI, with some effects occurring over multi-month lags (30). In contrast, this study’s environmental covariates were derived and summarised around participants’ residential communities, capturing variation at a substantially finer spatial scale than district- or regional-level averages. The absence of an association between NDVI and UGS risk should therefore not be interpreted as evidence that vegetation is unimportant but may reflect how NDVI was spatially summarised and its indirect representation of the aquatic habitats relevant to *Bulinus* snails and human water contact. Similarly, the one-month environmental lag may not fully capture the longer or cumulative pathways linking environmental conditions, snail dynamics, cercarial exposure and infection. Thus, differences between studies may reflect both genuine scale-dependent transmission processes and the spatial and temporal representation of environmental exposures.

In the malaria model, elevation exhibited a near-linear (EDF ≈ 1), steeply negative effect: an increase of approximately 125 metres from 50 to 175 m above sea level was associated with a decline in predicted malaria probability from 10% to 3%. Although elevation was not significantly associated with malaria risk in the univariate analysis (p = 0.121), it emerged as a significant protective predictor after adjustment for other covariates (p = 0.006), suggesting that confounding by correlated environmental factors may have masked its association in the unadjusted analysis. This gradient is consistent with the established role of microtopography in modulating local hydrology and the availability of productive *Anopheles* larval habitats, as even modest topographic rises can accelerate drainage and reduce the formation of shallow, stagnant pools required for larval development (73). For UGS, the minimum distance to a water body acted as a quasi-linear spatial proxy for cercarial exposure risk, while the proportion of surface water exhibited a markedly non-linear relationship (EDF = 2.86), with risk remaining near-flat until a landscape threshold of approximately 4% of water coverage was crossed, beyond which predicted probability accelerated sharply toward 50%. This threshold effect is consistent with the ecological carrying capacity required to sustain viable *Bulinus spp*. intermediate host populations. Recent species distribution modelling in the Lower Shire Valley identified areas along the Mwanza and Shire river systems as highly suitable habitats for the *Bulinus africanus* group, particularly in floodplain environments with aquatic vegetation. This is consistent with snail surveys documenting the widespread distribution and high abundance of these snails in Chikwawa District. (74).

Despite the relatively narrow age range of 8-12 years, age remained associated with infection risk for both malaria and urogenital schistosomiasis, with the pattern of association differing across ages. This finding is consistent with previous evidence that age-related variation in infection risk can persist within school-age populations, although the magnitude and direction of these associations vary between infections and settings. Studies in comparable school-age populations have reported age-related differences in infection risk across restricted age ranges (75,76), while a systematic review of 30 studies in Africa identified age as an important determinant of malaria-schistosomiasis co-infection, with infection risk generally concentrated among children aged 8-17 years (16). Previous studies have also reported different age profiles for the two infections, with malaria risk remaining substantial throughout the school-age period, whereas urogenital schistosomiasis often increases with age before reaching a peak in early adolescence (16,77,78). This pattern is also consistent with evidence from Malawi, where urogenital schistosomiasis prevalence has been reported to increase with age and peak around 11-13 years.

In the UGS model, infection probability increased sharply between ages 8 and 11 before levelling off at age 12 (EDF = 1.82). Although the present study cannot establish the mechanisms underlying this pattern, the increase may reflect age-related changes in water-contact behaviour as children become more independent and undertake activities in rivers and other freshwater environments. This interpretation is supported by the observed association between reported water contact and UGS infection in the present study, as well as previous studies from Malawi linking infection to proximity to open water and water-contact behaviour. In the study area, the high prevalence of UGS among schools located near the Shire and Mwanza rivers further highlights the potential importance of freshwater exposure in sustaining transmission (4,15).

### The role of irrigation and water infrastructure

Distance to irrigation infrastructure was associated non-linearly with UGS risk (EDF = 3.71), although the relatively wide confidence intervals warrant a cautions interpretation of its precise shape. The model suggested a decrease in predicted risk at shorter distances, followed by a relatively stable association at intermediate distances and a possible increase at greater distances. One possible explanation is that the relationship captures spatial variation in the distribution and characteristics of freshwater habitats within and beyond the main irrigation areas. While primary irrigation canals may be less suitable for *Bulinus* snail colonisation because of relatively high-water flow, slower-moving or stagnant water bodies with aquatic vegetation can provide more suitable habitats (74). Communities farther from the main irrigation infrastructures may also have access to smaller, informal water bodies, including secondary or tertiary canals, night-storage ponds, and smallholder irrigation furrows, which were not directly represented by the distance to irrigation infrastructures measure. These water bodies may provide opportunities for both snail habitat and human water contact. However, these mechanisms remain hypotheses because the study did not directly characterise the location, ecological suitability, or use of individual water bodies.

Additionally, the non-linear association with distance to irrigation infrastructure may partly reflect the rural-urban gradient and unmeasured socioeconomic factors rather than proximity to irrigation infrastructure itself. Areas surrounding the major schemes include relatively urbanised and economically active centres, including Nchalo near Illovo Sugar Estate, Kasinthula near the Kasinthula scheme, and Mbewe near Nkhate, which may share socioeconomic characteristics that differ from more rural areas farther from irrigation infrastructure. Large-scale irrigation programmes such as the SVTP, which will bring over 40,000 hectares under irrigation in Chikwawa and Nsanje, carry a plausible risk of amplifying vector-borne disease transmission through landscape transformation (6). This study finding that self-reported direct water contact was associated with a 1.54-fold increase in the odds of UGS infection reinforces the behavioural dimension of this underlying risk. Future engineering designs for the SVTP must embed mandatory concrete lining of tertiary drainage furrows and identify community water contact points for targeted snail surveillance and focal mollusciciding.

### Implications for targeted interventions

The marked sub-district heterogeneity and spatial separation of malaria and UGS hotspots support geographically differentiated rather than uniform intervention planning. The identified UGS hotspots around Mangulenje and Mandrede could be prioritised for intensified praziquantel-based treatment and complementary measures, including focal mollusciciding at identified exposure sites, improved access to protected water sources, and water, sanitation and hygiene interventions. In malaria hotspots, particularly the western low-elevation corridor, supplementary measures such as targeted larval source management and, where appropriate, spatial emanators could complement insecticide-treated nets and indoor residual spraying, guided by local entomological assessment. Such geotargeting may be particularly valuable as programmes face increasing financial and operational constraints (79–81) and as irrigation and other environmental changes alter transmission patterns (6,82,83). The risk surfaces generated here therefore provide a baseline for prioritising surveillance and interventions, while continued monitoring will be needed to detect spatial shifts in transmission and determine which interventions are appropriate and effective in specific communities.

## Study limitations

Several limitations must be acknowledged for this study. The highly significant spatial smooth terms in both models indicate substantial residual spatial clustering that is unaccounted for by observed covariates. This likely reflects unmeasured confounders, including household socioeconomic status, bed net utilisation rates, and spatial variation in *Anopheles* species composition and movement. Behavioural covariates, specifically self-reported water contact and net ownership, are susceptible to recall and social desirability bias, potentially underestimating exposure in communities where water contact is normalised. Finally, the extreme UGS risk spikes modelled at long distances from irrigation infrastructure were accompanied by substantially widened confidence intervals, reflecting data sparsity at the geographic margins. Peripheral predictions in these zones should be interpreted with appropriate caution. Additionally, the inclusion of school-aged children limits the generalisability of the findings to other age groups. Future community-based studies encompassing all age groups are therefore warranted to further characterise transmission patterns and determine whether the observed associations extend across the wider population. These limitations notwithstanding, the model architecture and the non-linear thresholds identified here provide a robust platform for informing targeted surveillance and intervention and should be revisited as longitudinal data accumulates.

## Conclusions

This study identified substantial sub-district spatial heterogeneity in malaria and urogenital schistosomiasis risk in Chikwawa District, despite district-wide co-endemicity. Spatial GAMs identified distinct environmental, demographic, and behavioural factors associated with each infection, with malaria risk associated with lower elevation, greater surface water coverage, older age, and urogenital schistosomiasis co-infection, while urogenital schistosomiasis was associated with irrigation infrastructure proximity, surface water and proximity to water bodies, distance to health facilities, male sex, water contact, and malaria co-infection. These associations should be interpreted within the set of covariates examined and may represent proxies for underlying transmission processes not directly measured in this study.

A key feature of the analysis was the geolocation of participants’ communities of residence rather than schools, enabling environmental exposures to be characterised in the communities where children live rather than using school surroundings as a proxy for residential exposure. This provided a more relevant spatial basis for identifying sub-district patterns and hotspots and for relating environmental conditions to disease risk. The spatial separation of malaria hotspots in the western low-elevation corridor from urogenital schistosomiasis hotspots in south-central and eastern communities further supports geographically differentiated control. In high-transmission malaria areas, supplementary measures such as targeted larval source management and, where appropriate, spatial emanators could be considered alongside insecticide-treated nets and indoor residual spraying. For urogenital schistosomiasis, focal mollusciciding, improved access to protected water sources, and community-level water, sanitation and hygiene interventions could complement preventive chemotherapy. These spatial findings provide a baseline for geographically targeted surveillance and intervention planning before expansion of irrigation under the SVTP, while further entomological, malacological, environmental, and epidemiological assessment is needed to determine which interventions are appropriate and effective in specific locations.

## Author contributions

**Blessings Chiepa**: Conceptualization, Data Curation, Formal Analysis, Investigation, Methodology, Software, Visualization, Writing – Original Draft Preparation, Writing – Review & Editing; **Priscilla Kapolo**: Data Curation, Writing – Review & Editing; **Rex Mbewe**: Supervision, Writing – Review & Editing; **James Chirombo**: Writing – Review & Editing; **Donnie Mategula**: Writing – Review & Editing; **Themba Mzilahowa**: Funding Acquisition, Supervision, Writing – Review & Editing **Christopher M. Jones**: Funding Acquisition, Supervision, Writing – Review & Editing **J. Russell Stothard**: Funding Acquisition, Supervision, Writing – Review & Editing, **Michelle C. Stanton**: Conceptualization, Funding Acquisition, Methodology, Supervision, Writing – Review & Editing

## Data sharing

All relevant summary data are provided within the manuscript and its Supporting Information files. The raw analytical dataset has been deposited in the Zenodo repository (https://doi.org/10.5281/zenodo.24677321). The dataset is currently under restricted access during the peer-review process, with private access provided to the journal editors and reviewers. The dataset will be made publicly accessible through Zenodo upon acceptance of the manuscript and before publication. It will be publicly accessible without restriction at under a Creative Commons Attribution 4.0 International (CC BY 4.0)] license.

## Data Availability

All relevant summary data are provided within the manuscript and its Supporting Information files. The underlying analytical dataset has been deposited in the Zenodo repository (https://doi.org/10.5281/zenodo.24677321) and will be made publicly available without restriction under a Creative Commons Attribution 4.0 International (CC BY 4.0) licence.

## Acknowledgments

The authors are grateful to the Chikwawa District Education Office, Health Office, Headteachers and parents of all the participants for allowing us to conduct the study. We are also grateful to Patience Korea, Bessie Ntaba and Sussie Crossman for their administrative support, Diksha Patel and Vincent Phiri for data management, Bright Mainga, Sam Jones, Solomon Ngwira, Nedson Kadzuwa, Steve Kumbale, and Boanerge Dyton for their work in the laboratory, Donales Kapira, Blessings Phiri, David Lally, Zione Kalyosi, Mirriam Msobwe, Mayamiko Chimenya, Clinton Nkolokosa, Gladys Zembere, Geoffrey Chaundwa, Kennedy Zembere, Emmanuel Harawa, Justin Jelason, Frank Mbalume, and Chancy Phiri for their assistance in field data collection, “Amuna” Davie Lowani and Hudson “JJ” Phiri for logistics, Wezzie Nyapigoti, the late Vincent Mkwinda, Sharon Nkwazi, Kersten Mkoola, and Yamikani Dickson for community engagement and communications and Evaristo Moda and Florence Ndadzera for making sure the laboratory is conducive for work.

Supporting information

## Supporting information

**S1 Fig. Exploratory relationship between continuous variables and malaria**

**S2 Fig. Exploratory relationship between continuous variables and urogenital schistosomiasis**

**S3 Fig. Calibration plots for malaria model classes**

**S4 Fig. Calibration plots for malaria spatial GAM**

**S5 Fig. Uncertainty for malaria risk map**

**S6 Fig. Calibration plots for UGS model classes**

**S7 Fig. Interpolated environmental covariates for UGS spatial GAM**

**S8 Fig. Interpolated environmental covariates for malaria spatial GAM**

**S1 Table. Malaria non-spatial best GAM results**

**S2 Table. Urogenital Schistosomiasis non-spatial best GAM results**

